# Comparing Quantile Regressions and a Tabular Foundation Model for Estimating Expected Future Clinical Laboratory Test Ranges

**DOI:** 10.64898/2026.12.17.26370556

**Authors:** Ruiqi Huang, Melissa D. Aczon, Long V. Ho, Timothy T. Cornell, Reid W. D. Farris, Akira Nishisaki, Daniel Tawfik, Tellen D. Bennett, Randall C. Wetzel, L. Nelson Sanchez-Pinto, Adam C. Dziorny, Sareen S. Shah

## Abstract

**Objectives:** Clinical prediction models are expected to report predictions and prediction confidence to inform decision making. Models can convey both by estimating a prediction interval (PI), a plausible range expected to contain the observed outcome, with a wider PI indicating lower confidence. We compared two traditional regression models and a pretrained tabular foundation model for estimating clinical laboratory PI in critically ill children.

**Methods:** We included pediatric intensive care unit (PICU) encounters with >1 complete blood count panel or basic metabolic panel tests from 8 ICUs (2012 - 2020) in the PICU Data Collaborative. We selected nine test components as targets. Using data from five sites, we trained Quantile Regression Forest with Extremely Randomized Trees (QRET), Extreme Gradient Boosting with quantile loss (QR-XGBoost), and a tabular foundation model (TabPFN-3) to predict laboratory PI for every subsequent test after the first. We compared models on three external sites using Winkler score, with lower scores indicating better performance.

**Results:** Across all nine laboratory targets, TabPFN-3 had lower Winkler Scores than QR-XGBoost and QRET, with a median paired difference of 1.8%-7.1% and 10.3%-29.8%, respectively. TabPFN-3 consistently outperformed other models (all p < 0.001), and QR-XGBoost outperformed QRET (all p < 0.001). TabPFN-3’s advantage over QR-XGBoost was greatest at smaller training sizes. Larger training set increased TabPFN-3’s inference cost with minimal performance gains.

**Conclusions:** TabPFN-3 and QR-XGBoost are promising for estimating laboratory PIs, with TabPFN-3 particularly well suited to small training sets and QR-XGBoost suited to computationally constrained environments.

**Graphical Abstract:** 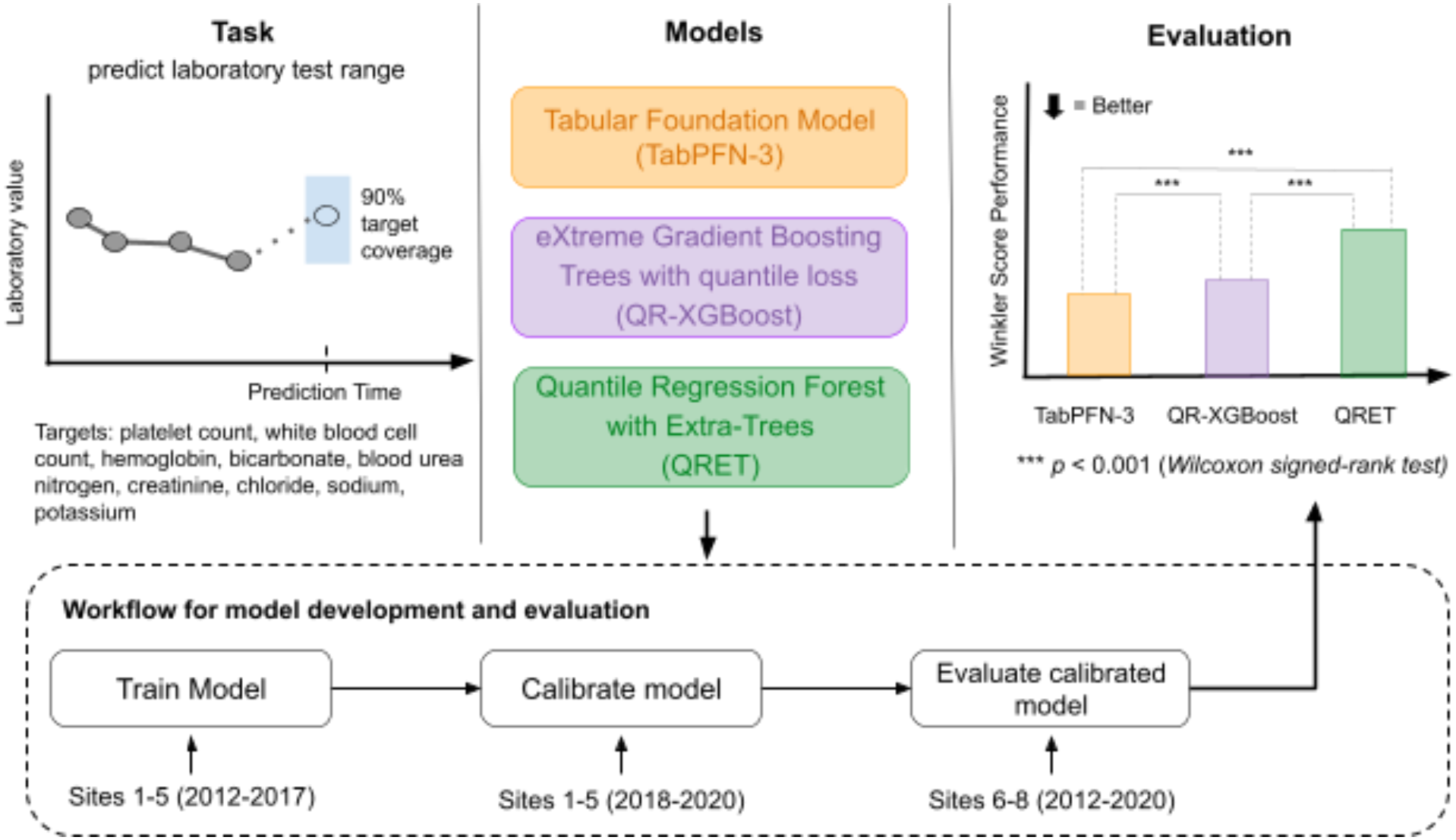

## BACKGROUND

Clinical machine learning (ML) models are increasingly used for decision support, but reporting a prediction alone is not sufficient to support clinical use.^1–5^ A model’s confidence in individual predictions can vary substantially, particularly for under-represented patient populations.^6^ Consequently, clinical prediction models should report prediction confidence to help clinicians decide when to trust model outputs, which is important for clinical adoption.^2–5,7,8^ For predictions of specific values, such as future laboratory test results, a range of plausible values, known as a prediction interval (PI) could be very informative.^5^ In particular, a wider PI suggests lower confidence, and clinicians may need to be more cautious when applying model outputs to clinical care.

Many modeling approaches have been proposed for generating PIs, but they differ in predictive performance and computational requirements. Traditional ML regression approaches include (1) quantile regressions that directly estimate conditional quantiles ^9–11^ and (2) probabilistic regressions that estimate the distribution of possible outcomes and subsequently select the desired quantiles.^12–14^ Recently developed tabular foundation models, pretrained on synthetic datasets, can perform probabilistic regression during inference without task-specific training and have shown promising performance on benchmark datasets.^15–19^ Traditional ML approaches for PI estimation have been applied in the finance and energy domains but rarely in the clinical domain.^20–24^ Moreover, comparisons of traditional ML models and foundational models have generally focused on benchmark classification and regression tasks,^16,19,25,26^ so it remains unknown how these approaches differ on clinical tasks.

Comparing PI approaches for predicting future laboratory test values for critically ill children is clinically relevant and important. Excessive laboratory testing is common and can be harmful, particularly for children.^27–30^ Accurate and highly confident laboratory predictions could help clinicians decide whether repeat testing is necessary. Prior laboratory prediction models have shown promise but have largely focused on adults, and their classification and regression formulations pose particular challenges when applied to children.^31–40^ Classification models discard information by dichotomizing continuous laboratory values based on reference ranges for each laboratory component, which vary in children and do not necessarily correspond to clinical decision limits.^32,34,35,40–42^ Predicting exact values would allow clinicians to incorporate important clinical context but are difficult to achieve with high accuracy.^35,43,44^ Predicting a patient-specific range of plausible laboratory test values could overcome the limitations of prior works, yet this has not been previously studied.

In this study, we developed and compared two traditional regression models (quantile regression and probabilistic regression) and a pretrained tabular foundation model for predicting clinical laboratory PIs in critically ill children. The secondary aim was to examine training and technical considerations for the tabular foundation model.

### Statement of Significance

|  |  |
|---|---|
| **Problem or Issue** | Frequent blood draws can harm critically ill children. Accurate and confident laboratory predictions could help clinicians decide whether a repeat test is needed. |
| **What is Already Known** | Most laboratory prediction studies have focused on adults, and their models typically predict a single value or classify results using reference ranges, which vary with age in children. |
| **What this Paper Adds** | This is the first study to develop and compare two traditional regression models and a pretrained tabular foundation model for estimating laboratory test ranges in critically ill children. It also examines the trade-offs between predictive performance and computational efficiency. |
| **Who would benefit from the new knowledge in this paper** | This study helps clinical informatics teams select suitable models for estimating plausible ranges of continuous outcomes across settings. Pediatric intensive care clinicians can also evaluate whether the predicted laboratory test ranges help inform the need for repeat testing. |

## METHODS

### Data Source

This retrospective study used de-identified, harmonized, multi-site electronic health record data from the PICU Data Collaborative (PDC).^45^ We included ICU admissions of children under 18 years old from eight participating sites between 2012 and 2020. Eligible admissions had at least two complete blood count (CBC) or two basic metabolic panel (BMP) tests performed during their hospital stay, with at least one performed in the ICU, because these tests are the most commonly ordered tests in the ICU.^46^ For each eligible admission, we analyzed data from up to 3 days before ICU admission to the end of ICU stay. CBC and BMP cohorts were analyzed separately.

### Prediction Targets

Nine core laboratory components from the CBC and BMP tests were selected as targets: hemoglobin, white blood cell count (WBC), platelet count, bicarbonate, blood urea nitrogen (BUN), creatinine, chloride, sodium, and potassium. For each target, the PI task was to predict a range within which observed laboratory values are expected to fall with 90% certainty (known as 90% coverage). Using data available before the time of draw, predictions were generated for all laboratory tests performed in the ICU with at least one preceding laboratory value (Figure 1).

**Figure 1.**
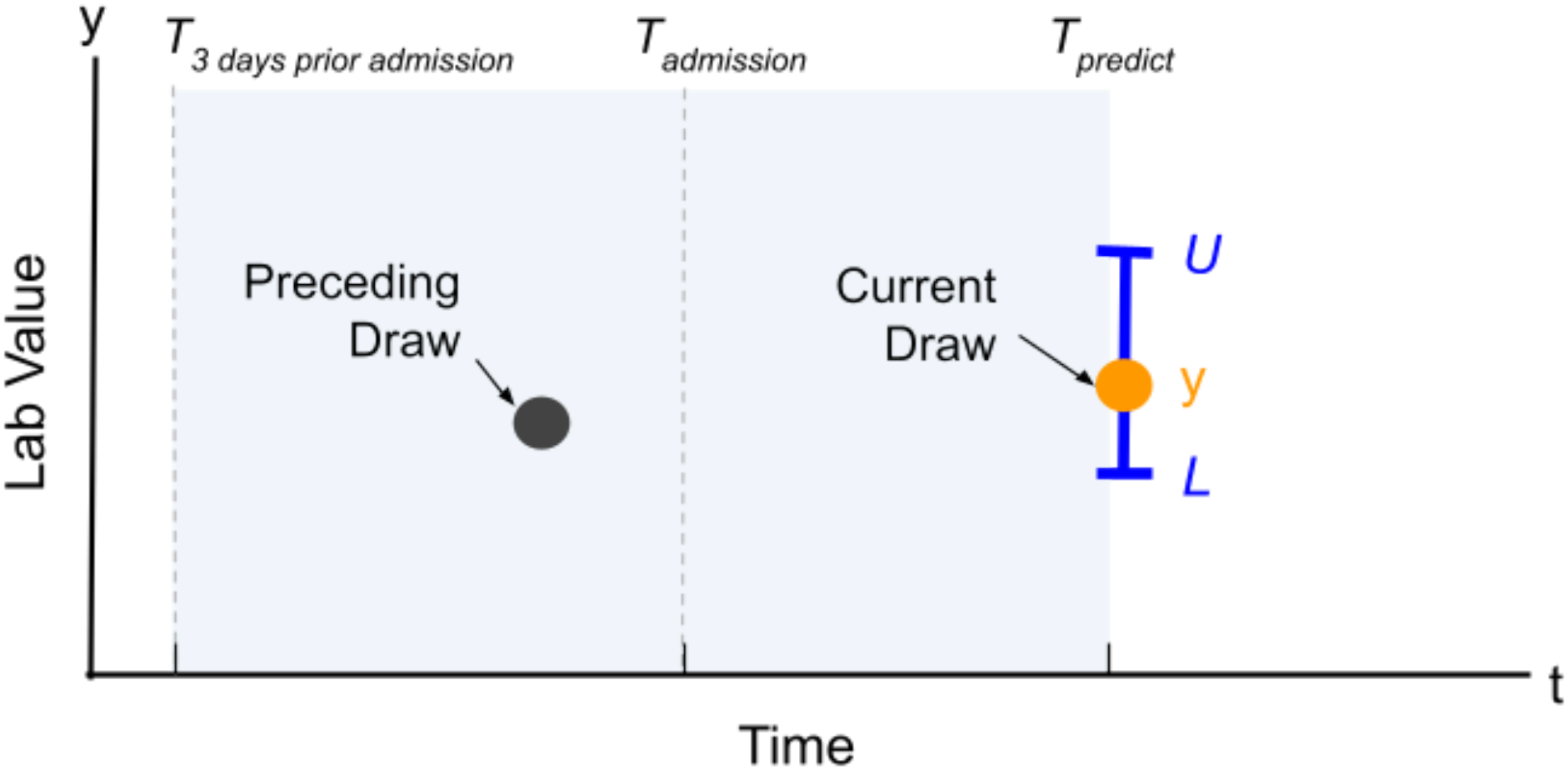
At prediction time (*T_predict_*), the task is to generate an interval (upper [U], lower [L]) using available data from up to 3 days before ICU admission and up to but not including *T_predict_*, which is also the laboratory test draw time. Predictions are generated for all ICU laboratory tests with at least one preceding laboratory value. In this diagram, the interval (blue) correctly predicts the observed laboratory value (y, orange).

### Data Partitioning

We partitioned the dataset by site and ICU admission year to evaluate generalization to external sites (Supplementary Figure S1). We developed models on data from Sites 1-5, while data from Sites 6-8 served as external test sets for model evaluation. The development set was further partitioned into sets for training (2012-2017) and validation (tuning and calibration, 2018-2020).

### Data Preprocessing and Feature Engineering

We derived input features from patient demographics, historical measurements of nine core laboratory components, and the timing of blood draws relative to ICU admission, which were previously identified as the most important predictors for laboratory prediction tasks.^32,44^ Supplementary Table S1 lists the feature set and describes how missing values were handled for each. Categorical features were one-hot encoded, and continuous variables were z-normalized to zero mean and unit variance. Normalization parameters (i.e., mean and variance) were learned from the training set and applied to the validation and test sets. All models used the same preprocessed feature set to ensure a fair comparison.

### Model Overview

We compared models from each of the three PI approaches: (1) eXtreme Gradient Boosting Trees with quantile loss ^9,47^ (QR-XGBoost) for quantile regression, (2) Quantile Regression Forest with Extremely Randomized Trees (QRET)^12,48^ for probabilistic regression, and (3) Tabular-Prior-Fitted-Networks-3 (TabPFN-3 from Prior Labs GmbH)^18^ for a pretrained tabular foundation regression model.

**QR-XGBoost** is a variant of the XGBoost model that estimates multiple specified quantiles of a variable by minimizing the quantile loss function:

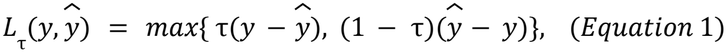

where *y* is the variable of interest, *ŷ* is the prediction for y, and τ is the desired quantile. Setting τ to 0.05 (to predict the 5th percentile) heavily penalizes overpredictions, while setting it to 0.95 (to predict the 95th percentile) heavily penalizes underpredictions. Because quantiles are learned independently from each other, quantile crossing (e.g., predicted 5th percentile > predicted 10th percentile) may occur, so predicted quantiles require post-processing to ensure proper ordering.

**QRET** is an adaptation of the Quantile Regression Forests (QRF) algorithm that uses Extremely Randomized Trees as the underlying tree-based ensemble model.^12,49^ QRF and QRET take advantage of additional information already contained in the ensemble of trees. Each tree is constructed by repeatedly splitting the training data so that the terminal leaf of a tree contains all the observed outcomes of similar training samples, which we refer to as leaf outcomes. When a new sample runs through a trained model, the sample propagates down to the terminal leaf of each tree. QRF and QRET return the empirical cumulative distribution function (ECDF) from the leaf outcomes. Because all quantiles are extracted from the same ECDF, they are inherently ordered.

**TabPFN-3** is a pretrained transformer model for probabilistic regression.^15–18^ The model uses weights learned during large-scale pretraining on synthetic datasets. It then learns a new task from labeled training examples through in-context learning (ICL) and makes predictions for test samples during inference. No additional model training or parameter updates are required. For each test sample, the model estimates a probabilistic distribution, and derived quantiles are inherently ordered.

### Model Training, Calibration, and Evaluation

For each of the nine laboratory targets, we followed the same model training, calibration, and evaluation process described in Supplementary Figure S2. We trained QR-XGBoost and QRET models on the training set and tuned the models’ hyperparameters (Supplementary Table S2) on the validation set using grid search. For TabPFN-3, we provided the training data as context and performed inference without task-specific training. All three models constructed PIs from the predicted 0.05 and 0.95 quantiles, and only quantiles from QR-XGBoost were sorted to prevent quantile crossing.

Because predicted quantiles do not ensure that the PI meets 90% empirical coverage, we applied Conformalized Quantile Regression framework (CQR)^50^ to calibrate the PI using the errors from the validation set. If a sample’s true value is inside the interval, then the error for that sample is negative; if it is outside, then the error is positive. An overall conformal adjustment is determined from the cumulative distribution of these errors at the desired coverage, and applied to the PI. We summarized the algorithm in Supplementary Figure S3.

The calibrated test set predictions were evaluated using the Winkler score,^51^ which accounts for both the width and accuracy of the PI (Figure 3). The score is the sum of the width of the PI and a penalty term for incorrect prediction. A lower Winkler score indicates better performance, with a theoretical score of 0 equal to a perfect prediction (e.g., the upper and lower bounds are equal to actual y value). Empirical coverage is the actual percentage of observed laboratory values that fell within their PIs.

For each of the nine prediction targets, we compared the models’ Winkler scores pairwise using the Wilcoxon signed-rank test, and described their median differences using the Hodges–Lehmann statistic.^52,53^ For visualizations, paired differences of Winkler score were also expressed as percent differences relative to the best-performing model for each prediction target, and 95% confidence intervals for the median difference were computed by bootstrap sampling the test set (10,000 bootstrap draws, each the same size as the test set). This made it possible to compare performance across targets with different underlying Winkler score ranges.

### Training and Technical Considerations for the Foundational Model

Because TabPFN-3 relies on ICL, the training set size affects both predictive performance and inference time. We explored this trade-off by varying the size of the training set while keeping the validation and test set sizes fixed.

The analysis compared the WBC TabPFN-3 model with the WBC QR-XGBoost model to provide a reference. Because of the computational cost constraints, we used fixed validation and test subsets to calibrate and evaluate the models. The original training set was randomly subsampled to create training sizes ranging from 100 samples to the full training set (261,460 samples), and the original validation and test sets were subsampled to a fixed subset of 15,000 observations each. For each training set size, we trained the models on the same subsampled training set, calibrated on the fixed validation subset, and evaluated on the fixed test subset using inference time and Winkler scores.

### Computational Environment

All computations were performed on a standard Azure GPU-accelerated virtual machine (NC_16as_T4_v3) equipped with one NVIDIA T4 16GB GPU VRAM, 110GB CPU memory, and 16 CPU cores.

## RESULTS

### Study Cohort

A total of 516,307 CBC tests from 80,802 ICU admissions were included in the CBC cohort, and 705,464 BMP tests from 93,107 ICU admissions were included in the BMP cohort. The model development set contained 77% of CBC tests and 72% of BMP tests, with the remainder in the respective test sets. Patient characteristics in the CBC and BMP cohorts are summarized in Table 1.

**Table 1.** Patient Characteristics for the CBC Cohort and BMP Cohort.

|  | CBC Cohort |  | BMP Cohort |  |
|  | Development Set | Test Set | Development Set | Test Set |
|---|---|---|---|---|
| Number of sites | 5 | 3 | 5 | 3 |
| Number of Laboratory Tests | 395,277 | 121,030 | 504,448 | 201,016 |
| Number of ICU Admissions | 58,711 | 22,091 | 64,569 | 28,538 |
| Number of Hospital Admissions | 50,903 | 19,984 | 55,928 | 26,037 |
| Number of Patients | 38,547 | 15,864 | 41,251 | 20,069 |
| Age at ICU Admission in years, n (%):<br>0 - 1<br>1 - 2<br>2 - 5<br>5 - 13<br>13 - 18 | 20,213 (34.4%)<br>5,167 (8.8%)<br>8,836 (15.0%)<br>13,905 (23.7%)<br>10,590 (18.0%) | 4,234 (19.2%)<br>2,127 (9.6%)<br>3,679 (16.7%)<br>6,708 (30.4%)<br>5,343 (24.2%) | 21,334 (33.0%)<br>5,857 (9.1%)<br>9,543 (14.8%)<br>15,549 (24.1%)<br>12,286 (19.0%) | 4,989 (17.5%)<br>2,893 (10.1%)<br>4,772 (16.7%)<br>8,759 (30.7%)<br>7,125 (25.0%) |
| Male, n (%) | 32,430 (55.2%) | 12,104 (54.8%) | 35,587 (55.1%) | 15,588 (54.6%) |
| ICU Length of Stay, Median (IQR) in days | 3.6 (1.8, 8.2) | 3.3 (1.6, 7.9) | 3.5 (1.8, 7.9) | 3.0 (1.5, 6.8) |
| ICU Mortality, n (%) | 2,165 (3.7%) | 813 (3.7%) | 2,173 (3.4%) | 843 (3.0%) |
| Number of laboratory tests within ICU admissions, median (IQR) | 3 (2, 7) | 3 (2, 5) | 4 (2, 8) | 3 (2, 7) |

### Model Performance

Table 2 summarizes the aggregate Winkler scores and PI widths for all three models across the nine laboratory targets on the external test set, at the 90% coverage. All models showed similar score variability. Across all targets, TabPFN-3 had lower Winkler Scores than QR-XGBoost and QRET, with a median paired difference of 1.8%-7.1% and 10.3%-29.8%, respectively (Figure 4). Figure 5 shows the cumulative distribution of Winkler scores across individual predictions for each model, where curves positioned farther to the left indicate a greater proportion of predictions with lower Winkler scores. TabPFN-3 and QR-XGBoost distributions were generally shifted toward lower scores relative to QRET, further indicating their lower Winkler scores across individual predictions. Pairwise comparisons confirmed the statistical differences in Winkler scores between all models, with TabPFN-3 outperforming QR-XGBoost and QRET, and QR-XGBoost outperforming QRET (all p < 0.001; Supplementary Table S3).

**Figure 2.**
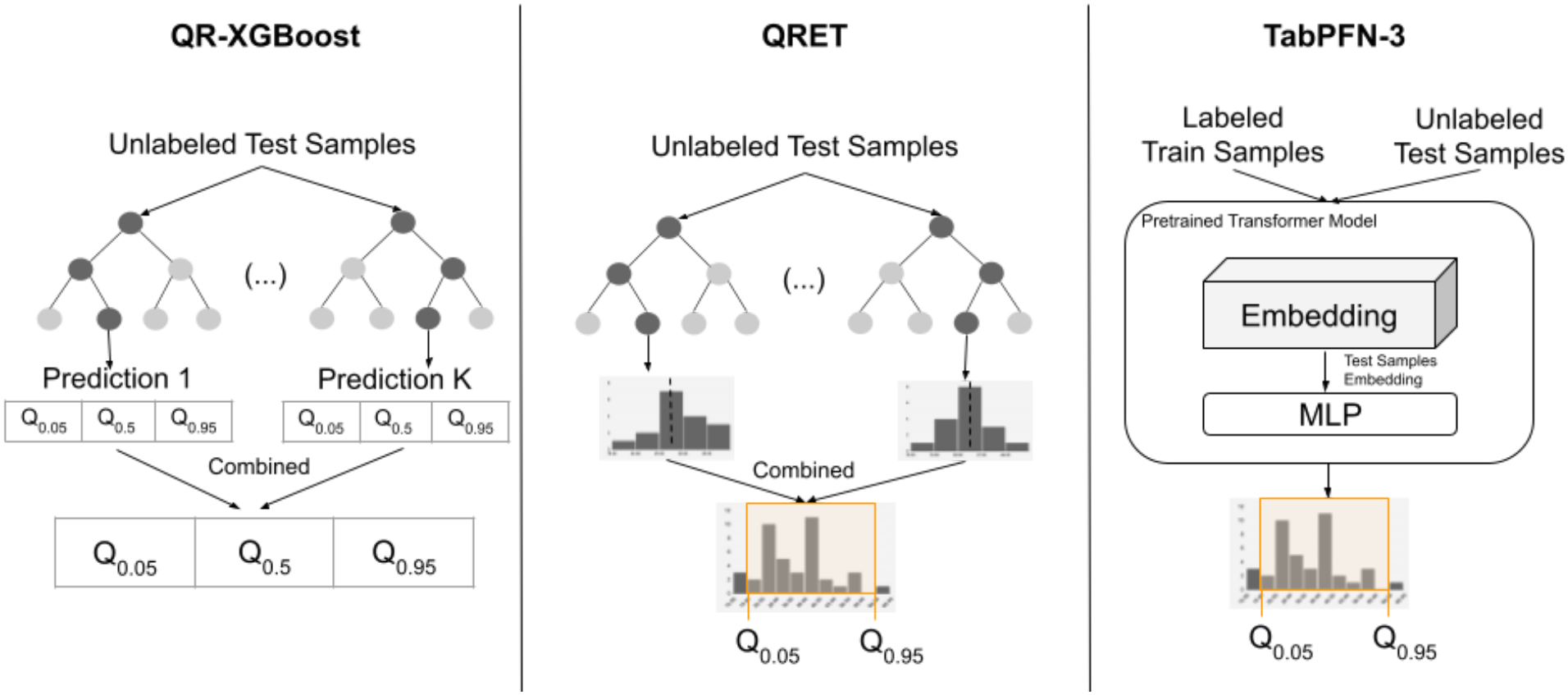
Overview of approaches generating PIs. During model training, the parameters of QR-XGBoost (left) and QRET (middle) are derived using the labeled training data. The trained models are subsequently given unlabeled test samples during inference time. In contrast, TabPFN-3 (right) is given both the labeled training set and unlabeled test samples at inference time.

**Figure 3.**
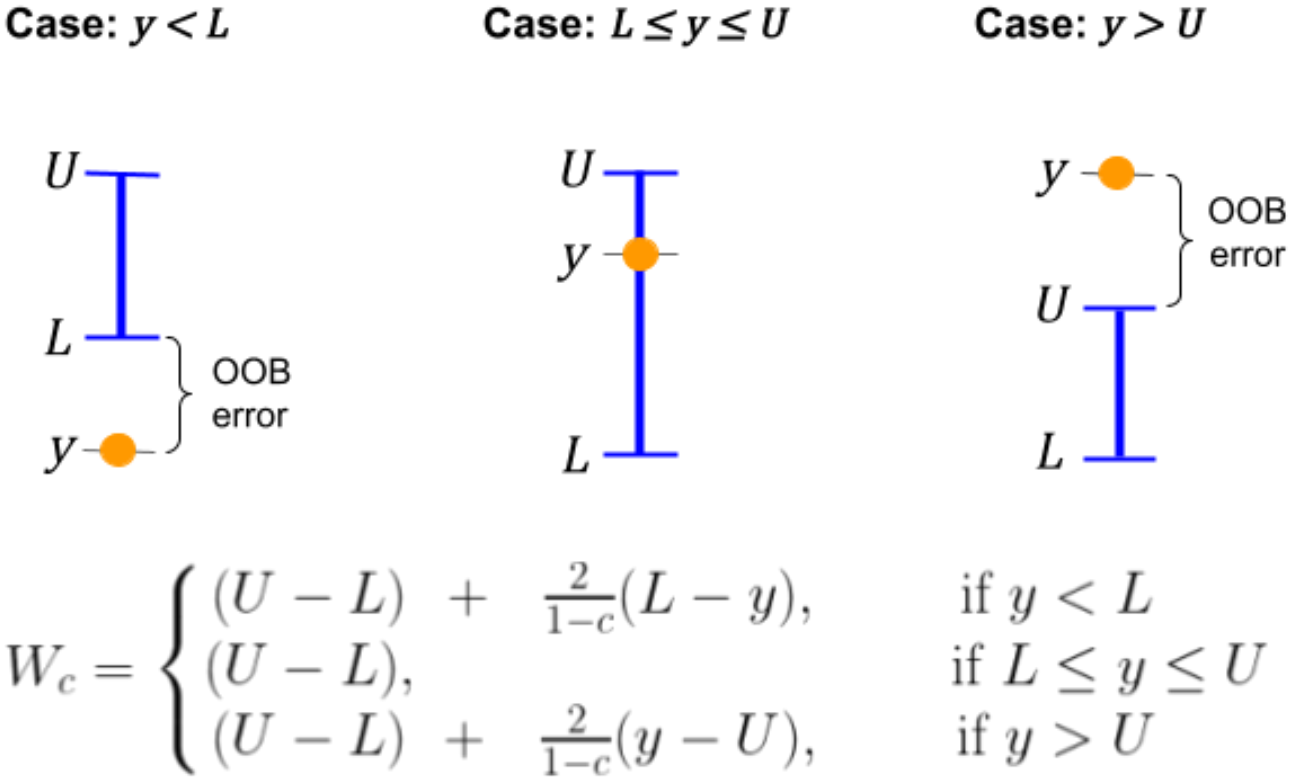
Illustration of the Winkler Score. The score penalizes wider intervals (first term) and imposes an additional distance- and coverage-based penalty when *y* falls outside the prediction interval (second term). In the second term, a larger desired coverage results in a larger scaling of the out-of-bound (OOB) error. (*U*, *L)*: upper and lower bounds of prediction interval; *y*: actual laboratory measurement; *c*: desired coverage.

**Figure 4.**
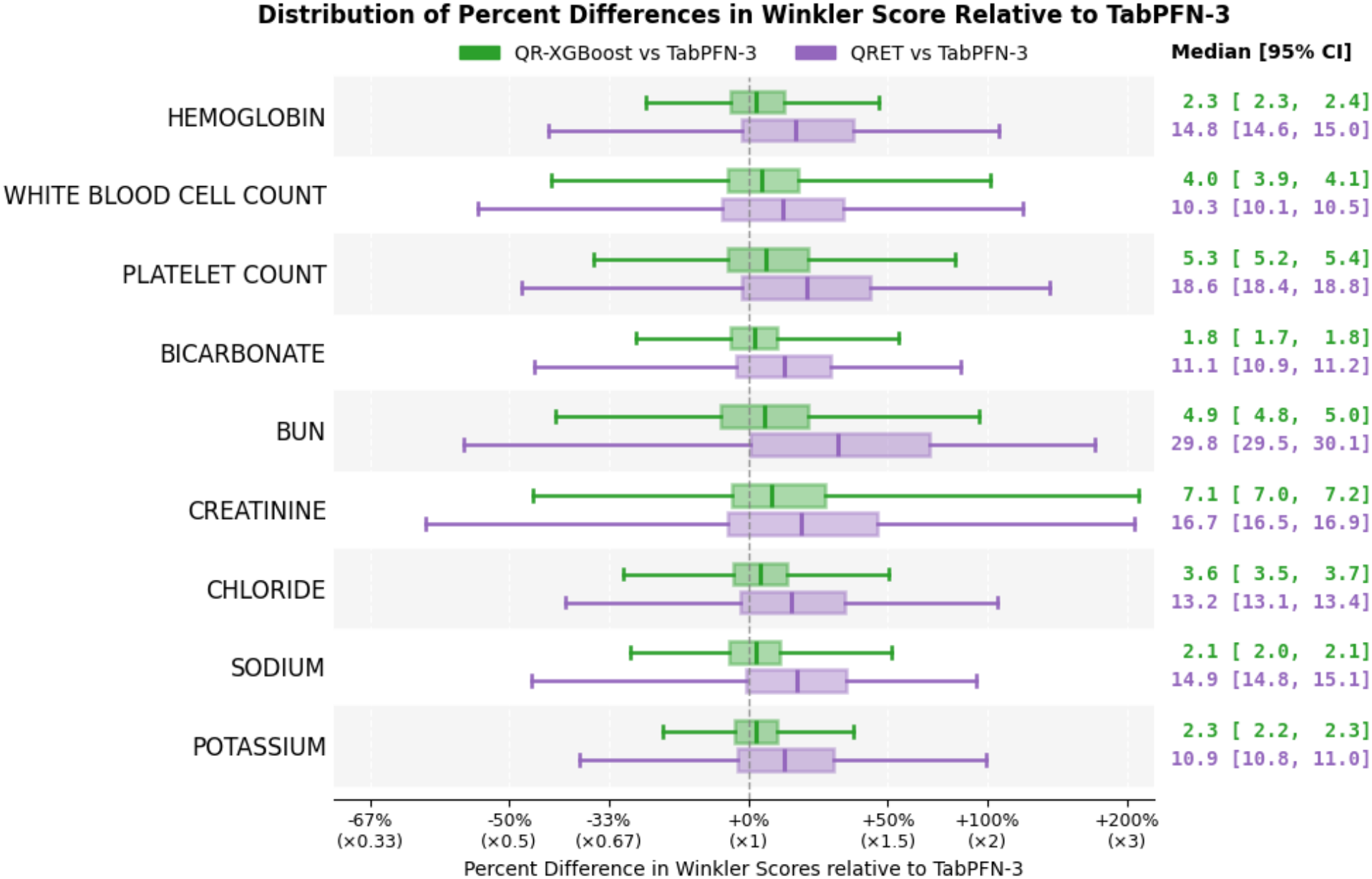
Distribution of percent differences in Winkler score relative to TabPFN-3. The right-shifted distributions show that QRET and QR-XGBoost had more predictions with higher Winkler scores than TabPFN-3. Relative differences between TabPFN-3 and QRET were noticeably larger than those between TabPFN-3 and QR-XGBoost. Each boxplot shows the median, interquartile range, and whiskers showing the 5th–95th percentiles. The right side panel shows the median relative difference with its 95% confidence interval.

**Figure 5.**
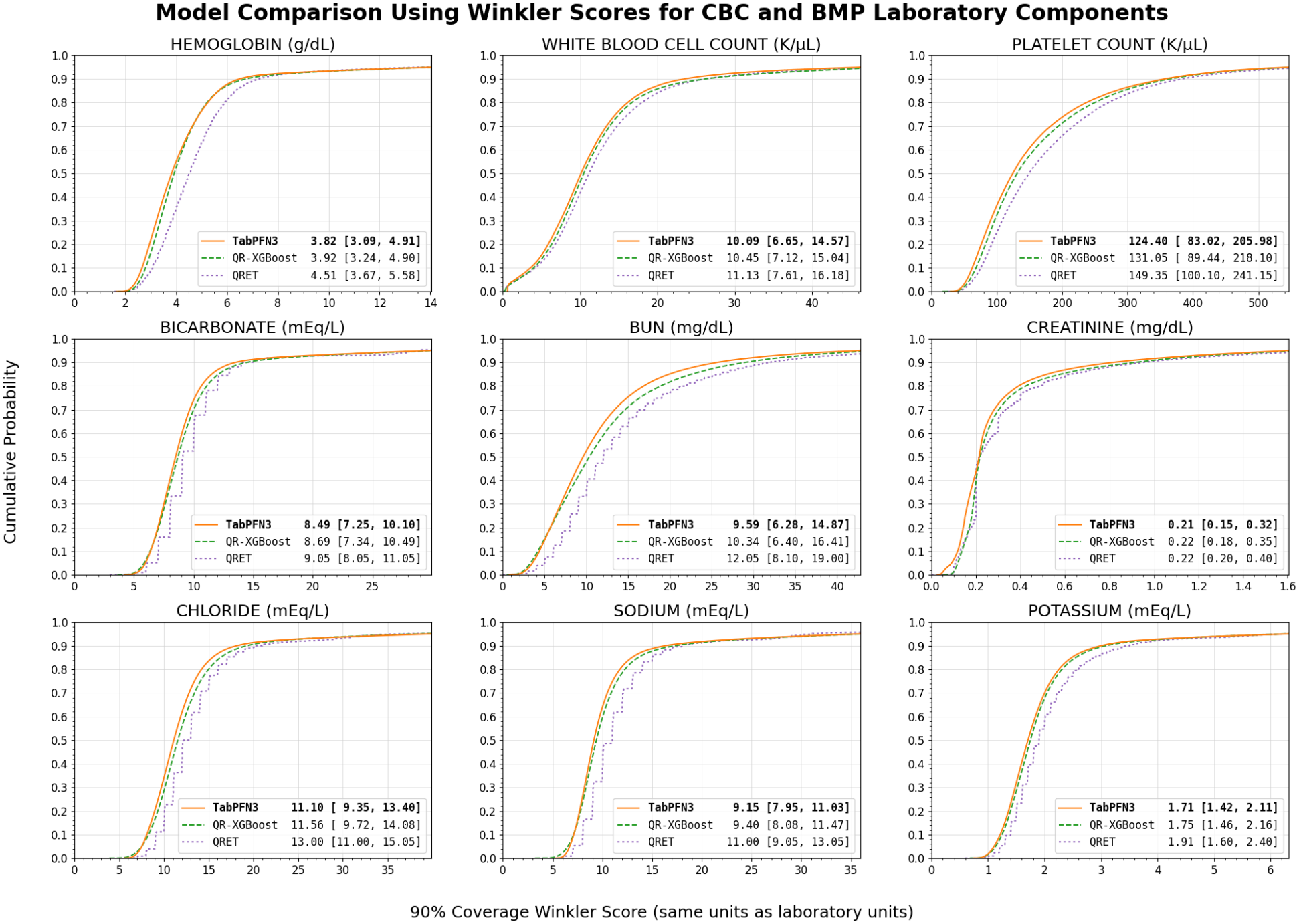
Comparison of cumulative distribution of Winkler scores from TabPFN-3, QR-XGBoost and QRET for CBC and BMP laboratory components. Plot legends show the median and interquartile range of the score from each model, with the best-performing model, TabPFN-3, bolded. Curves that rise more rapidly indicate a greater proportion of low Winkler scores, and the right tail reflects the performance for incorrect predictions.

**Table 2.** Winkler Score and Width Performances.

|  | Median (IQR) |  |  |
| **Laboratory Components** | TabPFN-3 | QR-XGBoost | QRET |
|---|---|---|---|
| HEMOGLOBIN (g/dL) |  |  |  |
| Winkler Scores | 3.82 (3.09, 4.91) | 3.92 (3.24, 4.90) | 4.51 (3.67, 5.58) |
| Width | 3.67 (3.02, 4.55) | 3.78 (3.18, 4.57) | 4.37 (3.58, 5.27) |
| WHITE BLOOD CELL COUNT (K/µL) |  |  |  |
| Winkler Scores | 10.09 (6.65, 14.57) | 10.45 (7.12, 15.04) | 11.13 (7.61, 16.18) |
| Width | 9.56 (6.39, 13.14) | 9.93 (6.86, 13.60) | 10.51 (7.29, 14.44) |
| PLATELET COUNT (K/µL) |  |  |  |
| Winkler Scores | 124.40 (83.02, 205.98) | 131.05 (89.44, 218.10) | 149.35 (100.10, 241.15) |
| Width | 116.46 (80.26, 179.45) | 122.66 (86.57, 191.82) | 139.70 (96.40, 215.45) |
| BICARBONATE (mEq/L) |  |  |  |
| Winkler Scores | 8.49 (7.25, 10.10) | 8.69 (7.34, 10.49) | 9.05 (8.05, 11.05) |
| Width | 8.25 (7.13, 9.53) | 8.41 (7.19, 9.81) | 9.05 (8.00, 11.00) |
| BUN (mg/dL) |  |  |  |
| Winkler Scores | 9.59 (6.28, 14.87) | 10.34 (6.40, 16.41) | 12.05 (8.10, 19.00) |
| Width | 8.90 (5.96, 13.01) | 9.50 (5.95, 14.23) | 11.10 (8.05, 17.00) |
| CREATININE (mg/dL) |  |  |  |
| Winkler Scores | 0.21 (0.15, 0.32) | 0.22 (0.18, 0.35) | 0.22 (0.20, 0.40) |
| Width | 0.21 (0.15, 0.28) | 0.21 (0.18, 0.30) | 0.20 (0.19, 0.35) |
| CHLORIDE (mEq/L) |  |  |  |
| Winkler Scores | 11.10 (9.35, 13.40) | 11.56 (9.72, 14.08) | 13.00 (11.00, 15.05) |
| Width | 10.80 (9.20, 12.65) | 11.23 (9.55, 13.24) | 12.05 (11.00, 14.10) |
| SODIUM (mEq/L) |  |  |  |
| Winkler Scores | 9.15 (7.95, 11.03) | 9.40 (8.08, 11.47) | 11.00 (9.05, 13.05) |
| Width | 8.91 (7.84, 10.30) | 9.12 (7.94, 10.65) | 10.10 (9.00, 12.05) |
| POTASSIUM (mEq/L) |  |  |  |
| Winkler Scores | 1.71 (1.42, 2.11) | 1.75 (1.46, 2.16) | 1.91 (1.60, 2.40) |
| Width | 1.66 (1.40, 1.97) | 1.70 (1.43, 2.01) | 1.81 (1.51, 2.21) |

Supplementary Table S4 provides details for the components that contribute to the Winkler score and the adjustment for calibration. All models achieved approximately 90% empirical coverage after calibration. The OOB errors, which were small compared to the widths, were also similar across models. This suggests that the differences in Winkler scores were primarily driven by differences in widths; TabPFN-3 produced the tightest prediction intervals (Table 2, Supplementary Figure S4 and S5).

### Training Set Size and Inference Tradeoffs for TabPFN-3

Figure 6A shows the empirical coverage of the uncalibrated and calibrated predictions of both TabPFN-3 and QR-XGBoost across different training set sizes. Without calibration, TabPFN-3 predictions on the test set achieved 90% empirical coverage with 100 training samples but approximately 86% with larger training sets. In contrast, the empirical coverage of QR-XGBoost’s uncalibrated predictions started low and improved substantially toward target coverage with more training data, from 39% at 100 samples to 86% at 50,000 or more samples.

**Figure 6.**
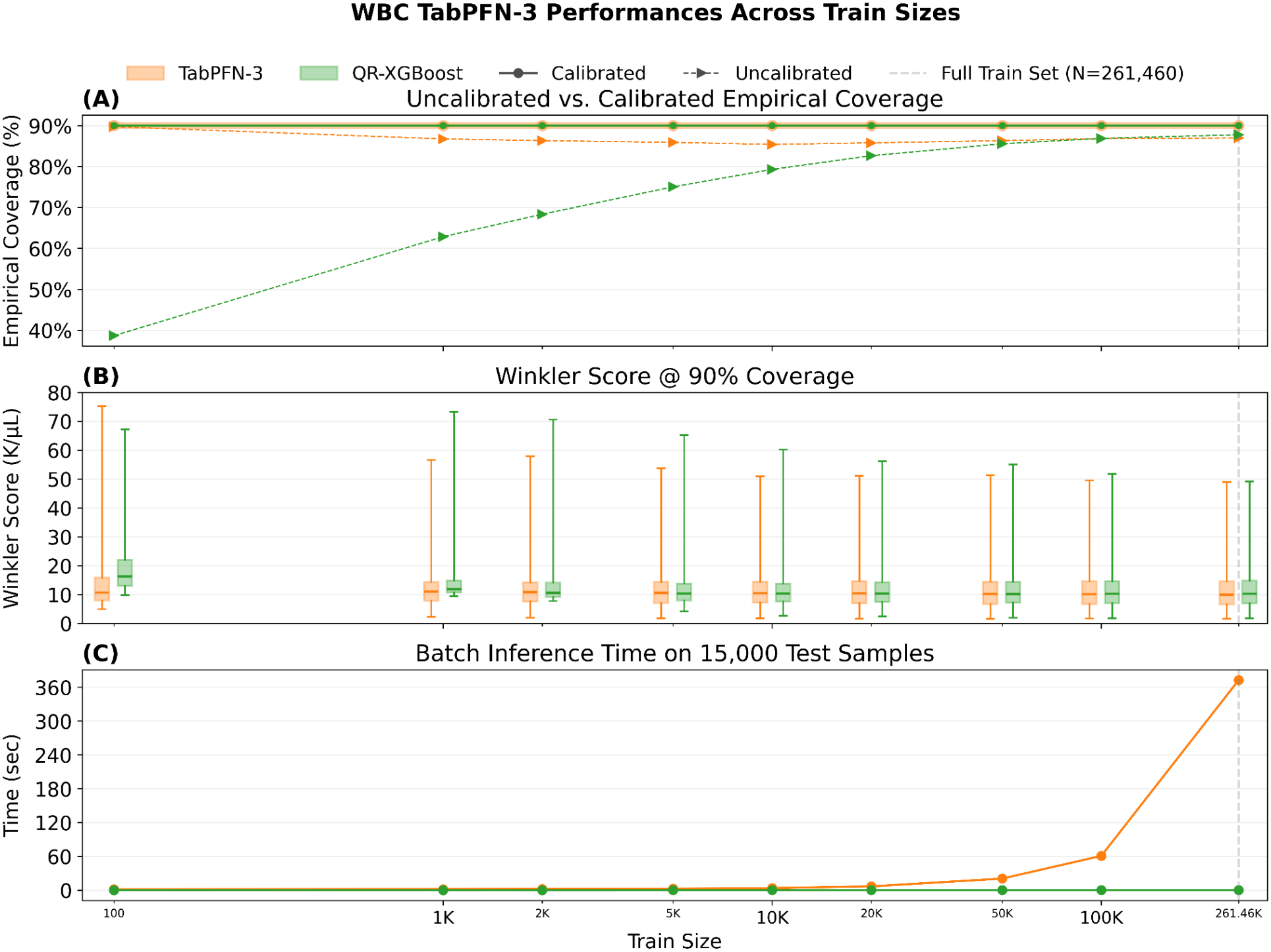
Comparison of predictive performance and computational cost for TabPFN-3 and QR-XGBoost across training set sizes on the WBC dataset. (A) Before calibration, TabPFN-3 maintains at approximately 86% coverage even with as few as 100 training samples, whereas QR-XGBoost showed substantial undercoverage at sample sizes below 50,000. Both models meet 90% empirical coverage after calibration. (B) Box plots (median and IQR) with whiskers (5th and 95th percentiles) of Winkler score distributions show Winkler score improved with more training data for both models. (C) Batch inference on 15,000 test samples shows that TabPFN-3 inference time increases with training context size, while QR-XGBoost’s inference time remains relatively constant and substantially faster than TabPFN-3’.

The Winkler scores of the calibrated predictions from TabPFN-3 improved with more training data (Figure 6B). Paired comparisons of TabPFN-3 Winkler scores at each training-set size against those with the full training set confirmed statistically significant differences (Supplementary Table S5). However, the differences diminished at 5,000 training samples (1.9% of the full training set of 261,460), and lost statistical significance at 200,000 samples (median paired Winkler difference (95% CI): 0.00 (−0.00, 0.01); P = 0.285). When given the same training data, TabPFN-3 consistently outperformed QR-XGBoost across all training-set sizes (Supplementary Table S6), with the largest performance difference observed at 100 training samples (median paired Winkler difference [95% CI]: 5.33 [5.18, 5.47]; P < 0.001).

Better TabPFN-3 performance with larger training set size came at higher inference costs (Figure 6C). TabPFN-3’s inference time on a batch of 15,000 test samples increased from 2 to 373 seconds as the training set expanded to full training set, whereas QR-XGBoost completed the same task in less than one second.

## DISCUSSION

This is the first study to develop and compare traditional regression models and a pretrained tabular foundation model for estimating clinical laboratory prediction intervals (PIs) in critically ill children. We extended prior benchmark works evaluating classification and regression tasks to a clinical PI task and examined how training set size affects predictive performance and computational requirements for TabPFN-3 and QR-XGBoost. Our analyses suggest that the modeling approaches should be selected based on predictive performance and technical considerations.

### Our main findings showed that TabPFN-3 outperformed QR-XGBoost and QRET, and

QR-XGBoost outperformed QRET across all nine laboratory components (Supplementary Table S3). QR-XGBoost underperformed TabPFN-3 on smaller datasets, and the gap narrowed as the dataset size increased (Figure 6). Although there are no directly comparable prior studies, our findings were consistent with prior regression benchmarks.^15–18,54^ Earlier tabular foundation models performed at least comparably to the best-performing traditional ML models including boosting and bagging methods, and particularly well on small- and medium-sized datasets.^15–18,54^

Differences in Winkler scores were driven by the difference in PI widths, with QRET having noticeably wider PIs than TabPFN-3 and QR-XGBoost (Supplementary Figures S4-S5). This result is likely a consequence of the underlying principles and construction of the Extremely Randomized Trees (ET). The individual trees are designed to be low-bias, high-variance, and decorrelated with each other; ensembling them reduces the overall variance of their mean prediction.^49,49,55^ This construction means that the contents of the terminal leaves where a new sample lands often have a wide distribution of outcomes from which quantiles are extracted. The principle that makes ET models robust to noise leads to wide QRET-generated PIs. In contrast, QR-XGBoost directly estimates each quantile by building trees sequentially to reduce bias. This design can lead to quantile crossings that need post-processing and narrower PI widths with lower empirical coverage than QRET’s without calibration.

One possible explanation for QR-XGBoost underperforming TabPFN-3 on smaller datasets is that QR-XGBoost’s direct optimization of target quantiles requires sufficient data at the extreme quantiles, where observations are sparse.^47^ Consistent with this, Figure 6 shows that increasing the amount of training data improved the uncalibrated empirical coverage of QR-XGBoost from 39% to 86%, highlighting the importance of calibration. In contrast, TabPFN-3 maintained at least 86% empirical coverage across different dataset sizes. TabPFN-3’s exposure to diverse distributions during pretraining may have helped it generalize more effectively where data are sparse. Thus, TabPFN-3 may be preferable over QR-XGBoost for PI tasks when data are limited.

Model choice for laboratory test prediction should be based on both model performance and technical considerations. TabPFN-3 consistently outperformed QR-XGBoost, but the absolute differences were small and unlikely to be clinically meaningful for many targets. For example, the median difference in hemoglobin interval width was approximately 0.1 g/dL, which is no larger than the reported precision in clinical practice. Consequently, computational efficiency may be an important consideration: TabPFN-3 requires GPU hardware for efficient computation and has a slow inference time, highlighting the need for further optimization of training set size. For example, TabPFN-3 achieved performance comparable to the full training set using only 5,000 training samples, while maintaining an acceptable inference time of approximately 2 seconds for TabPFN-3 across 15,000 predictions on an NVIDIA T4 GPU. TabPFN-3’s inference time and the required GPU hardware are unlikely to pose major limitations for our intended clinical deployment, which would generate daily predictions for all patients in an ICU with fewer than 30 beds. For other clinical tasks that require larger training contexts and inference batch size, GPUs with bigger VRAM capacity (e.g., NVIDIA A100) can improve the overall inference throughput. When TabPFN-3’s GPU computational requirements cannot be met, QR-XGBoost is a competitive CPU-compatible alternative with only modest differences in predictive performance.

PIs themselves differ meaningfully across laboratory components in their potential to inform decision making. The median creatinine interval width was 0.21 mg/dL, which is narrower than the 0.3 mg/dL increase that defines stage 1 acute kidney injury.^56^ By contrast, the median platelet count interval width of 116 K/uL may span typical transfusion thresholds depending on the patient.^57^ But interval width alone does not determine actionability. A wide interval that lies completely on one side of a decision threshold may still support deferring a laboratory draw, and a narrow interval straddling that threshold may not. Interpreting the utility of an individual PI requires significant context including but not limited to patient trajectory and institutional practice, which is out of scope for this study.

This study has several limitations. First, the models were trained using a relatively small feature set. This may have limited the absolute predictive performance and prevented the models from fully realizing the potential of their architectures. The effect of the number of input features on TabPFN-3’s inference time was also not investigated. Future studies should explore expanded feature sets, including additional physiological markers, historical laboratory test values, and clinical interventions (e.g., blood transfusion and medication use). Second, we only evaluated the models’ predictions on 5th and 95th quantiles, rather than on the full distribution. Future studies could optimize quantile levels to achieve the desired confidence. Third, only one laboratory target was studied in the training set size experiments, and only one fixed-size set for calibration was used. All of these factors limit the interpretation of both performance and inference time comparisons. Future studies should explore these questions.

In conclusion, TabPFN-3 and QR-XGBoost are promising approaches for generating laboratory prediction intervals. TabPFN-3 is preferable when predictive performance and data efficiency are prioritized, while QR-XGBoost is more practical for better computational efficiency. Future work should identify the clinical contexts, patient populations, and laboratory value ranges in which prediction intervals are sufficiently reliable and actionable to support clinical decision-making and reduce unnecessary testing.

## DECLARATION

### Ethics Approval and Consent to Participate

The study was conducted in accordance with the Declaration of Helsinki. Since the study used fully deidentified data from the PICU collaborative, it was considered as non-human subject research. The table below details the IRB determinations at each site used in this study. Ethics approval and the requirement for informed consent from all participants was deemed unnecessary at the participating sites.

| **Institutional Review Board** | **Study Number** | **Approval Date** | **Title** | **Review Requirement** |
|---|---|---|---|---|
| **Ann & Robert H. Lurie Children’s Hospital of Chicago** | 2019-3123 | Dec 6, 2019 | PICU Data Collaborative | Exempt |
| **Children’s Hospital Los Angeles** | CCI-09-00312 | Apr 25, 2010 | Advanced Computational Framework for Decision Support in Critically Ill Children | Expedited |
| **Children’s Hospital of<br>Philadelphia** | 19-017116 | Jan 6, 2020 | Pediatric Critical Care Data Collaborative | Exempt |
| **Colorado Multiple Institution Review Board** | 19-2628 | Sep 27, 2021 | PICU Data Collaborative | Exempt |
| **Northwell Health** | 19-0942 | Nov 14, 2019 | Data Collaborative for Pediatric Intensive Care Units | Exempt |
| **Seattle Children’s Hospital** | 994 | Apr 18, 2018 | Pediatric Critical Care Data Collaborative | Expedited |
| **Stanford University** | 53207 | Apr 19, 2021 | High-Resolution Data Collaborative for Pediatric Intensive Care Units | Expedited |
| **University of Rochester** | 5325 | Sep 22, 2020 | Pediatric Critical Care Data Collaborative: Facilitating | Exempt |
|  |  |  | Anonymized Data Aggregation |  |

### Availability of data and materials

The datasets generated and/or analyzed during the current study are not publicly available due to data use agreements signed by all member sites of the PICU Data Collaborative. Data may be made available from the authors upon reasonable request, subject to approval from the PICU Data Collaborative.

## Acknowledgements

We thank Eugene Laksana for helpful discussions and Aleksandra Kretsu for assisting with data aggregation. We also acknowledge the use of ChatGPT 5.6 for grammar checks and Claude Opus 5.5 for generating code to refine the styling and presentation of visualizations. All

AI-generated outputs were subject to author oversight, review, and verification.

## Authors’ Contributions

SSS, RH, and MDA conceptualized this study. Study design and methodology were designed by RH, SSS, MDA, and LVH. Data acquisition was performed by SSS, RWF, TDB, TTC, AN, DT, RCW, LNSP, and ACD. RH led the software development, implementation, and visualization.

RH, MDA, and SSS performed the formal analysis and interpretation, and drafted the initial manuscript. All authors reviewed, edited, and approved the final manuscript. SSS, ACD, and RCW acquired funding to support the study.

