## Supplementary Materials for "Comparing Quantile Regressions and a Tabular Foundation Model for Estimating Expected Future Clinical Laboratory Test Ranges"

#### List of Abbreviations

BMP: Basic metabolic panel

BUN: Blood urea nitrogen

CBC: Complete blood count

CI: Confidence Interval

#### Figures and Tables for Method Section

| Year of ICU Admission | Sites 1 - 5 | Sites 6 - 8 |
| --- | --- | --- |
| 2012-2017 | Training Set | External Test Set |
| 2018-2020 | Validation Set | |

**Figure S1.** The dataset (8 sites, 2012 - 2020) was partitioned into training, validation, and external test sets. Models were developed using the training set, tuned and calibrated on the validation set, and evaluated on the external test set.

**Table S1.** Panel-specific input features and imputation techniques used. For each CBC prediction target, the feature set included hemoglobin, platelet count, and white blood cell count historical measurements. For each BMP prediction target, the feature set included BUN, bicarbonate, creatinine, chloride, sodium, and potassium historical measurements.

Quantile-based features are calculated at the 5th, 10th, 50th, 90th, and 95th percentiles.

| Input category | Input columns/patterns | Description | Missing-Value Imputation |
| --- | --- | --- | --- |
| Demographic Features | age_years,<br>sex | Patient-level demographic features were used as static features. | None |
| prediction-time features | prediction_time_since_icu_admit_hr | Prediction time since ICU admission time | None |
| | prediction_time_relative_to_train_los | Prediction time since ICU admission (standardized by training-set ICU Length of Stay) | None |
| Recent Drawtimes (all normalized relative to ICU admission time) | prev_draw_time_hr_1,<br>prev_draw_time_hr_2,<br>prev_draw_time_hr_3 | Prior laboratory draw times for the most recent, second-most recent, and third-most recent draw | Missing prior draw times were backward-filled using the most recent draw time (e.g., if the third-most recent draw time is missing, it is filled with the second-most recent available draw time) |
| Recent Drawtime Intervals | gap_index_to_prev_draw_hr,<br>gap_prev_to_2nd_prev_draw_hr,<br>gap_2nd_prev_to_3rd_prev_draw_hr | Time between consecutive laboratory measurements: index to previous, previous to second previous, and second previous to third previous. | Zero-impute |
| Historical Draw-time Interval Summary | draw_interval_median_hr,<br>draw_interval_max_hr,<br>draw_interval_min_hr,<br>draw_interval_sd_hr | Historical sampling frequency summaries, including the median, shortest, longest, and variability of draw-time intervals within the ICU encounter | None |
| Historical laboratory values | prev_{lab},<br>prev2_{lab},<br>prev3_{lab} | The most recent, second-most recent, and third-most recent observed values. If earlier values are unavailable, they are filled using the most recent available value. | Missing historical laboratory values are backward-filled using the most recent historical lab value. |
| Time since | time_since_min_{lab}_hr, | Time elapsed since the lowest and | None |

| | | | |
| --- | --- | --- | --- |
| laboratory extrema | time_since_max_{lab}_hr | highest observed values for each laboratory component. | |
| Prior laboratory change features | prev_change_{lab} | Difference between the second-most recent and third-most recent laboratory measurements. | Zero impute |
| laboratory trend features | 1st_order_{lab} | Predicted laboratory value was linearly extrapolated laboratory based on most recent measured laboratory and slope between the two most recent measurements $y_N = y_{t-1} + dt_{(t,\ t-1)} * \frac{dy}{dt}_{t-1,t-2}$ | Most recent prior value |
| | 2nd_order_{lab} | Predicted laboratory value was estimated by fitting a rolling quadratic function to the three most recent measurements and extrapolating to the current measurement | Most recent 1st order value |
| Last-value lookup quantiles | last_value_lookup_{lab}_{quantile} | Predicted laboratory value was estimated from the observed laboratory value ($y_{t-1}$) from the train set. The last observed laboratory test values($y_{t-1}$) were divided into 10 decile groups, and a CDF of $y_t$ was constructed for each group. At each prediction time, the predicted laboratory quantile was derived from the CDF specific to the last-laboratory group. | None |
| Last-change lookup quantiles (complex feature engineering) | last_change_lookup_{lab}_{quantile} | Predicted laboratory value was estimated from the observed changes in the train set. The last observed changes ($dy_{t-1,t-2}$) were divided into 10 decile groups, and a CDF of subsequent changes ($dy_{t,t-1}$) was constructed for each group. At each prediction time, a quantile from the bin-specific CDF was added to the most recent laboratory value ($y_{t-1}$) to estimate the laboratory quantile. | None |

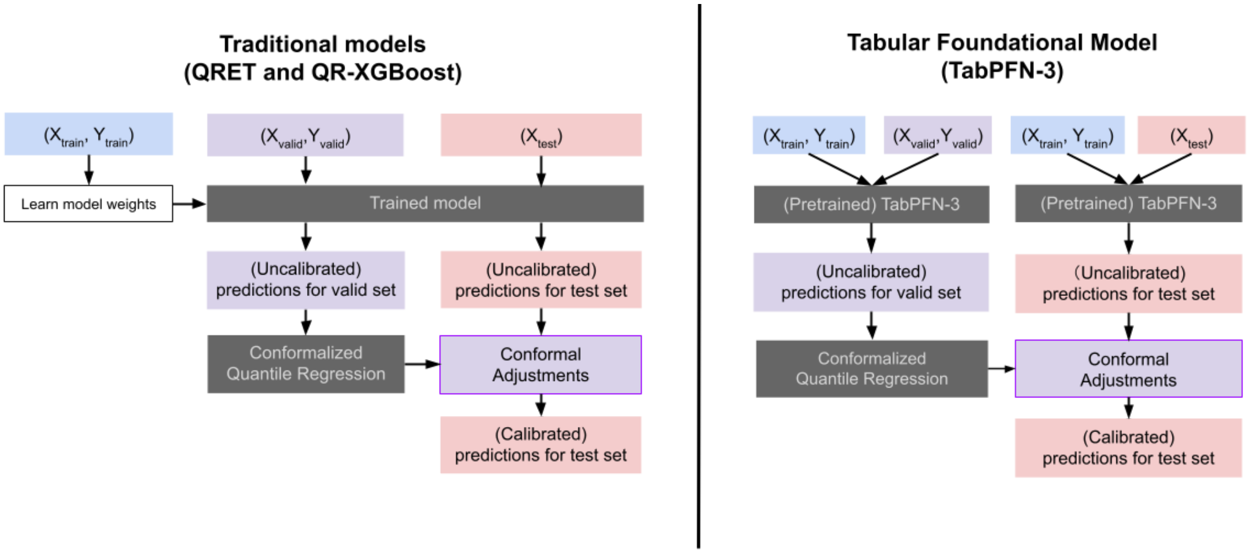


**Figure S2.** Flow of model training and calibration with conformal adjustments.

**Table S2.** Hyperparameter search spaces used to optimize the model parameters of QRET and QR-XGBoost (e.g., split nodes and cut points). For each model, grid search identified the optimal combination, with a fixed random seed used to ensure reproducibility. The optimal parameters for QRET were identical across all 9 laboratory targets: hemoglobin, platelet count, white blood cell count, bicarbonate, blood urea nitrogen, creatinine, chloride, sodium, and potassium. The optimal parameters for QR-XGBoost were identical except for the number of optimal boosted rounds.

| Model | Hyperparameter | Value Tested | Optimal Value |
| --- | ---: | ---: | ---: |
| QRET | Criterion | {squared_error} | squared_error |
| | n_estimators | {100, 200, 500} | 100 |
| | max_depth | {Default (None), 10, 20, 40} | Default (None) |
| | min_samples_split | {2, 5} | 5 |
| | max_features | {sqrt} | sqrt |

| | | | |
|---|---:|---:|---:|
| | bootstrap | {True} | True |
| | max_leaf_nodes | {None (default)} | None |
| | min_impurity_decrease | {0.0 (default)} | 0.0 (default) |
| | max_samples | {None (default)} | None |
| | random_seed | {0} | 0 |
| QR-XGBoost | objective | {reg:quantileerror} | reg:quantileerror |
| | quantile_levels | {[0.05,0.1,0.5,0.9,0.95]} | [0.05,0.1,0.5,0.9,0.95] |
| | tree_method | {histogram optimized} | histogram optimized |
| | learning_rate | {0.04, 0.1, 0.3} | 0.3 |
| | alpha (L1) | {0, 0.01} | 0 |
| | lambda (L2) | {0, 0.01} | 0 |
| | subsample | {n, 0.2, 1} | 1 |
| | num_boost_round | {200} | HGB: 200<br>PLTS: 189<br>WBC: 200<br>BICARBONATE: 200<br>BUN: 200<br>CREATININE: 200<br>CHLORIDE: 167<br>SODIUM: 186<br>POTASSIUM: 200 |
| | early_stopping_rounds | {5} | – |
| | random_seed | 0 | 0 |

**Algorithm 1** Conformalized Quantile Regression (CQR) Calibration

**Inputs:**
Calibration set $\mathcal{D}_{\text{cal}} = \{(L_i, U_i, y_i)\}_{i=1}^{N}$
Test set $\mathcal{D}_{\text{test}} = \{(L_j, U_j)\}_{j=1}^{M}$
Target coverage $c$

**Outputs:** Calibrated test set intervals $\{(L_j^{\text{cal}}, U_j^{\text{cal}})\}_{j=1}^{M}$

*Calculate conformity score (calibration set)*
**for** $i = 1$ to $N$ **do**
$\quad s_i \leftarrow \max(L_i - y_i,\ y_i - U_i)$
**end for**

*Learn conformal adjustment from quantile of conformity scores*
Sort $\{s_1, \ldots, s_N\}$ ascending
$k \leftarrow \lceil (N) * (c) \rceil$
$\delta \leftarrow s_{(k)}$

*Calibrate test predictions using conformal adjustment (test set)*
**for** $j = 1$ to $M$ **do**
$\quad L_j^{\text{cal}} \leftarrow L_j - \delta$
$\quad U_j^{\text{cal}} \leftarrow U_j + \delta$
**end for**
**return** $\{(L_j^{\text{cal}}, U_j^{\text{cal}})\}_{j=1}^{M}$

**Figure S3.** Conformalized quantile regression algorithm. This framework learns a fixed adjustment from the distribution of conformity scores on a calibration set, then applies it to correct the predicted intervals. Each conformity score measures the distance of the observed value from the nearest interval bound, capturing both undercoverage and overcoverage. The desired coverage level (90% in our case) determines which quantile of the conformity score distribution is taken as the adjustment. When the model is miscalibrated, the (non-zero) adjustment is applied symmetrically to both bounds: positive adjustment widens the prediction interval, and negative adjustment narrows it.

### Figures and Tables for Result Section

**Table S3**. Pairwise comparison of Winkler scores showed statistically significant differences among TabPFN-3, QR-XGBoost, and QRET. The pairwise differences between TabPFN-3 and QR-XGBoost were smaller, and larger between TabPFN-3 and QRET.

| **Laboratory Component** | **Hodges-Lehmann Median Winkler Difference (95% CI)** | | | **Wilcoxon Signed Rank Test of Winkler Differences (p-value)** | | |
|---|---|---|---|---|---|---|
| | QR-XGBoost – TabPFN-3 | QRET – TabPFN-3 | QRET – QR-XGBoost | QR-XGBoos – TabPFN-3 | QRET – TabPFN-3 | QRET – QR-XGBoost |
| HEMOGLOBIN (g/dL) | 0.09 (0.09, 0.10) | 0.59 (0.58, 0.60) | 0.49 (0.49, 0.50) | <0.001 *** | <0.001 *** | <0.001 *** |
| WHITE BLOOD CELL COUNT (K/μL) | 0.39 (0.38, 0.40) | 1.02 (1.00, 1.03) | 0.52 (0.50, 0.54) | <0.001 *** | <0.001 *** | <0.001 *** |
| PLATELET COUNT (K/μL) | 7.13 (6.98, 7.28) | 22.70 (22.43, 22.96) | 15.24 (14.96, 15.52) | <0.001 *** | <0.001 *** | <0.001 *** |
| BICARBONATE (mEq/L) | 0.16 (0.16, 0.17) | 0.94 (0.93, 0.95) | 0.75 (0.74, 0.76) | <0.001 *** | <0.001 *** | <0.001 *** |
| BUN (mg/dL) | 0.55 (0.54, 0.56) | 2.68 (2.66, 2.70) | 2.05 (2.03, 2.07) | <0.001 *** | <0.001 *** | <0.001 *** |
| CREATININE (mg/dL) | 0.02 (0.02, 0.02) | 0.04 (0.04, 0.04) | 0.01 (0.01, 0.01) | <0.001 *** | <0.001 *** | <0.001 *** |
| CHLORIDE (mEq/L) | 0.41 (0.40, 0.42) | 1.51 (1.50, 1.52) | 1.08 (1.07, 1.09) | <0.001 *** | <0.001 *** | <0.001 *** |
| POTASSIUM (mEq/L) | 0.04 (0.04, 0.04) | 0.20 (0.20, 0.20) | 0.16 (0.15, 0.16) | <0.001 *** | <0.001 *** | <0.001 *** |
| SODIUM (mEq/L) | 0.20 (0.19, 0.20) | 1.43 (1.41, 1.44) | 1.20 (1.19, 1.22) | <0.001 *** | <0.001 *** | <0.001 *** |

**Table S4**. Performance of TabPFN-3, QR-XGBoost, and QRET in terms of empirical coverage, Out-of-Bound error (for incorrect predictions only), predicted interval width, and applied conformal adjustment across all laboratory components.

| Laboratory Component | Metric | TabPFN-3 | QR-XGBoost | QRET |
| --- | --- | --- | --- | --- |
| HEMOGLOBIN | Empirical Coverage, %(n) | 89.7% (108,585/121,030) | 89.6% (108,444/121,030) | 90.3% (109,268/121,030) |
| | Out-Of-Bound Error, Median (IQR) in g/dL | 0.49 (0.20, 1.03) | 0.48 (0.19, 1.01) | 0.50 (0.20, 1.01) |
| | Width, Median (IQR) in g/dL | 3.67 (3.02, 4.55) | 3.78 (3.18, 4.57) | 4.37 (3.58, 5.27) |
| | Conformal Adjustment Applied in g/dL | 0.10 | 0.06 | 0.09 |
| WHITE BLOOD CELL COUNT | Empirical Coverage, %(n) | 89.5% (108,355/121,030) | 89.5% (108,319/121,030) | 89.4% (108,200/121,030) |
| | Out-Of-Bound Error, Median (IQR) in K/µL | 1.22 (0.45, 2.98) | 1.15 (0.39, 2.80) | 1.24 (0.44, 3.04) |
| | Width, Median (IQR) in K/µL | 9.56 (6.39, 13.14) | 9.93 (6.86, 13.60) | 10.51 (7.29, 14.44) |
| | Conformal Adjustment Applied in K/µL | 0.15 | 0.02 | 0.05 |
| PLATELET COUNT | Empirical Coverage, %(n) | 90.0% (108,910/121,030) | 90.1% (109034/121,030) | 90.4% (109,404/121,030) |
| | Out-Of-Bound Error, Median (IQR) in K/µL | 17.55 (6.26, 42.59) | 16.78 (5.85, 41.38) | 18.73 (6.00, 47.14) |
| | Width, Median (IQR) in K/µL | 116.46 (80.26, 179.45) | 122.66 (86.57, 191.82) | 139.70 (96.40, 215.45) |
| | Conformal Adjustment Applied in K/µL | 2.85 | 1.66 | 0.00 |
| BICARBONATE | Empirical Coverage, %(n) | 89.5% (179,946/201,016) | 89.4% (179,632/201,016) | 92.9% (186,809/201,016) |
| | Out-Of-Bound Error, Median (IQR) in mEq/L | 1.00 (0.42, 2.04) | 1.00 (0.42, 2.02) | 1.95 (1.00, 2.95) |
| | Width, Median (IQR) in mEq/L | 8.25 (7.13, 9.53) | 8.41 (7.19, 9.81) | 9.05 (8.00, 11.00) |

| | | | | |
|---|---|---:|---:|---:|
| | Conformal Adjustment Applied in mEq/L | 0.18 | 0.09 | 0.00 |
| BUN | Empirical Coverage, %(n) | 89.0% (178,872/201,016) | 88.8% (178,420/201,016) | 93.7% (188,380/201,016) |
| | Out-Of-Bound Error, Median (IQR) in mg/dL | 1.02 (0.40, 2.44) | 0.95 (0.37, 2.22) | 1.95 (1.00, 3.00) |
| | Width, Median (IQR) in mg/dL | 8.90 (5.96, 13.01) | 9.50 (5.95, 14.23) | 11.10 (8.05, 17.00) |
| | Conformal Adjustment Applied in mg/dL | 0.16 | 0.00 | 0.00 |
| CREATININE | Empirical Coverage, %(n) | 90.9% (182,699/201,016) | 90.5% (181,993/201,016) | 94.6% (190,121/201,016) |
| | Out-Of-Bound Error, Median (IQR) in mg/dL | 0.04 (0.01, 0.08) | 0.02 (0.01, 0.07) | 0.06 (0.02, 0.10) |
| | Width, Median (IQR) in mg/dL | 0.21 (0.15, 0.28) | 0.21 (0.18, 0.30) | 0.20 (0.19, 0.35) |
| | Conformal Adjustment Applied in mg/dL | 0.00 | 0.00 | 0.00 |
| CHLORIDE | Empirical Coverage, %(n) | 90.2% (181,244/201,016) | 90.4% (181,681/201,016) | 92.6% (186,146/201,016) |
| | Out-Of-Bound Error, Median (IQR) in mEq/L | 1.46 (0.58, 3.11) | 1.43 (0.57, 3.06) | 2.00 (1.00, 4.00) |
| | Width, Median (IQR) in mEq/L | 10.80 (9.20, 12.65) | 11.23 (9.55, 13.24) | 12.05 (11.00, 14.10) |
| | Conformal Adjustment Applied in mEq/L | 0.34 | 0.23 | 0.00 |
| SODIUM | Empirical Coverage, %(n) | 89.3% (179,508/201,016) | 89.2% (179,296/201,016) | 93.0% (187,031/201,016) |
| | Out-Of-Bound Error, Median (IQR) in mEq/L | 1.19 (0.48, 2.57) | 1.19 (0.47, 2.55) | 2.00 (1.00, 3.00) |

| | | | | |
|---|---|---:|---:|---:|
| | Width, Median (IQR) in mEq/L | 8.91 (7.84, 10.30) | 9.12 (7.94, 10.65) | 10.10 (9.00, 12.05) |
| | Conformal Adjustment Applied in mEq/L | 0.09 | -0.03 | 0.00 |
| POTASSIUM | Empirical Coverage, %(n) | 90.0% (180,989/201,016) | 90.0% (180,959/201,016) | 91.9% (184,691/201,016) |
| | Out-Of-Bound Error, Median (IQR) in mEq/L | 0.23 (0.09, 0.50) | 0.22 (0.09, 0.50) | 0.30 (0.10, 0.60) |
| | Width, Median (IQR) in mEq/L | 1.66 (1.40, 1.97) | 1.70 (1.43, 2.01) | 1.81 (1.51, 2.21) |
| | Conformal Adjustment Applied in mEq/L | 0.04 | 0.04 | 0.00 |

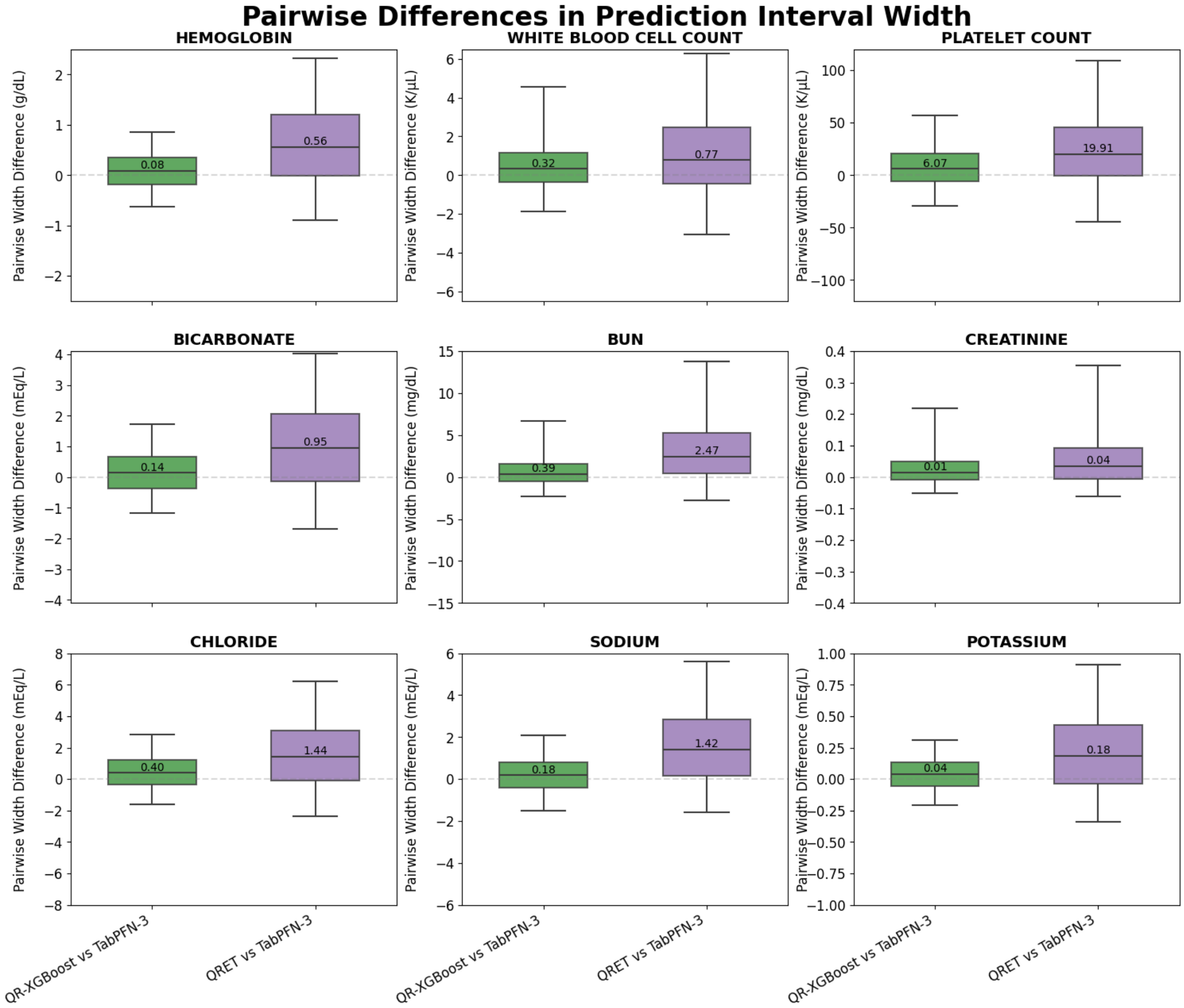


**Figure S4.** Pairwise differences in prediction interval width (first model minus second model) shows that QR-XGBoost and QRET produce wider intervals than TabPFN-3. Boxes and whiskers represent the interquartile range and the 5th and 95th percentiles. The horizontal dashed line indicates no difference; positive values indicate wider intervals for the first model, negative values indicate wider intervals for the second model.

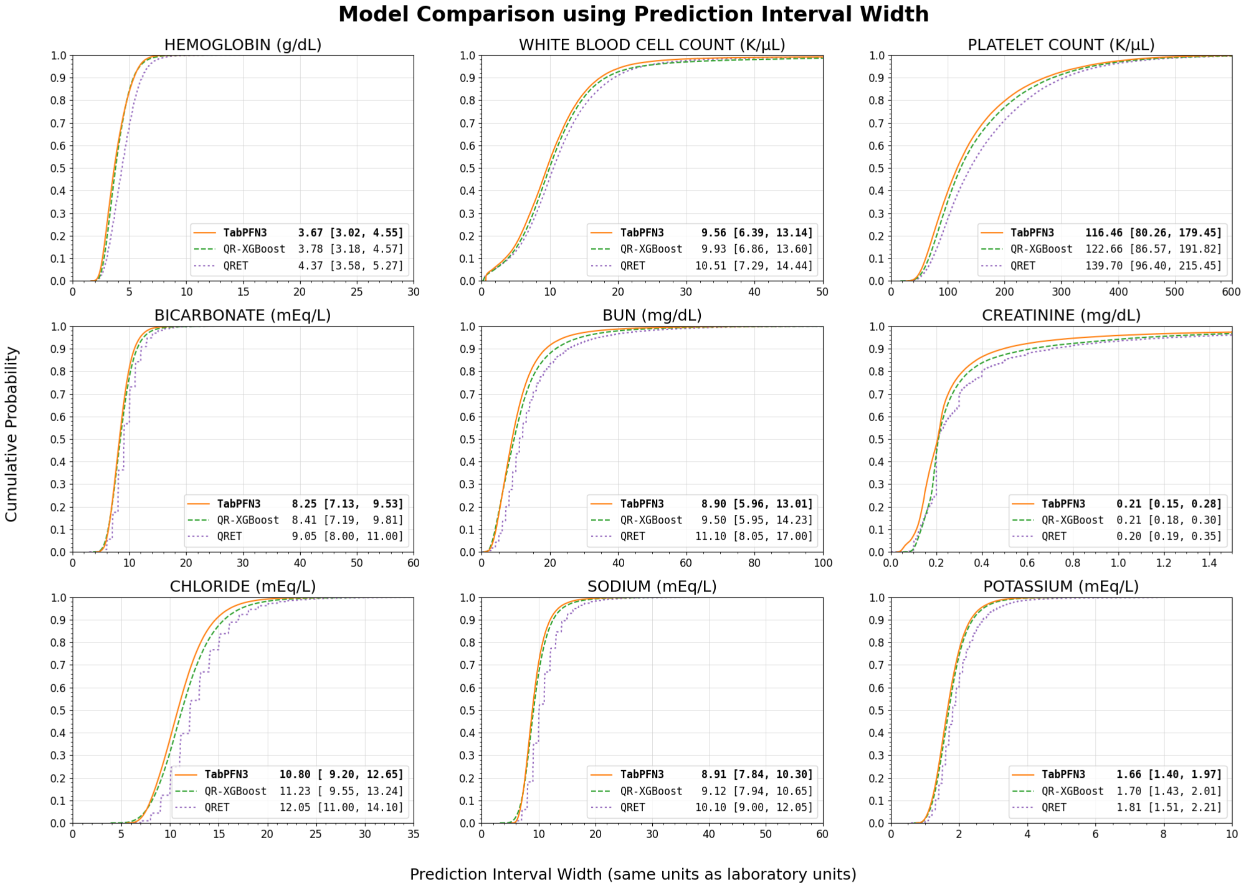


**Figure S5.** Empirical cumulative distribution of prediction interval widths for TabPFN-3, QR-XGBoost, and QRET. Widths are reported in the original units of each laboratory component, with the median and interquartile range (IQR) shown in the legends.

**Table S5.** Winkler Score paired differences between TabPFN-3 and QR-XGBoost trained on the full training set and models trained on smaller sets.

| Comparison | Train Sizes (vs. Full Set of 261,460) | Hodges-Lehmann Median Winkler Difference (95% CI) | Wilcoxon Signed Rank Test (p-value) |
| --- | ---: | ---: | ---: |
| TabPFN-3 | 100 | 1.87 (1.81, 1.93) | <0.001 *** |
| | 500 | 1.15 (1.10, 1.20) | <0.001 *** |
| | 1,000 | 0.70 (0.66, 0.74) | <0.001 *** |
| | 2,000 | 0.55 (0.51, 0.59) | <0.001 *** |
| | 5,000 | 0.28 (0.24, 0.31) | <0.001 *** |
| | 8,000 | 0.26 (0.23, 0.29) | <0.001 *** |
| | 10,000 | 0.28 (0.25, 0.31) | <0.001 *** |
| | 15,000 | 0.24 (0.22, 0.27) | <0.001 *** |
| | 20,000 | 0.19 (0.16, 0.21) | <0.001 *** |
| | 30,000 | 0.14 (0.12, 0.16) | <0.001 *** |
| | 40,000 | 0.09 (0.08, 0.11) | <0.001 *** |
| | 50,000 | 0.03 (0.02, 0.05) | <0.001 *** |
| | 80,000 | 0.04 (0.03, 0.05) | <0.001 *** |
| | 100,000 | 0.08 (0.06, 0.09) | <0.001 *** |
| | 200,000 | 0.00 (-0.00, 0.01) | 0.285 |
| QR-XGBoost | 100 | 7.26 (7.09, 7.42) | <0.001 *** |
| | 500 | 4.40 (4.27, 4.53) | <0.001 *** |
| | 1,000 | 3.07 (2.97, 3.18) | <0.001 *** |
| | 2,000 | 1.96 (1.88, 2.03) | <0.001 *** |
| | 5,000 | 0.76 (0.71, 0.81) | <0.001 *** |
| | 8,000 | 0.53 (0.48, 0.57) | <0.001 *** |
| | 10,000 | 0.38 (0.34, 0.42) | <0.001 *** |

| | | | |
|---|---:|---:|---:|
| | 15,000 | 0.33 (0.30, 0.36) | <0.001 *** |
| | 20,000 | 0.26 (0.23, 0.29) | <0.001 *** |
| | 30,000 | 0.11 (0.09, 0.14) | <0.001 *** |
| | 40,000 | 0.09 (0.06, 0.11) | <0.001 *** |
| | 50,000 | 0.03 (0.01, 0.06) | 0.003 ** |
| | 80,000 | 0.04 (0.02, 0.06) | <0.001 *** |
| | 100,000 | 0.03 (0.02, 0.05) | <0.001 *** |
| | 200,000 | 0.02 (0.00, 0.03) | 0.008 ** |

**Table S6.** TabPFN-3 consistently outperformed QR-XGBoost in Winkler Score across identical training sets, highlighting its robust performance and greater data efficiency across training set sizes.

| Comparison | Train Sizes | Hodges-Lehmann Median Winkler Difference (95% CI) | Wilcoxon Signed Rank Test (p-value) |
|---|---:|---:|---:|
| QR-XGBoost vs TabPFN-3 | 100 | 5.33 (5.18, 5.47) | <0.001 *** |
| | 500 | 3.21 (3.08, 3.35) | <0.001 *** |
| | 1,000 | 2.49 (2.38, 2.60) | <0.001 *** |
| | 2,000 | 1.53 (1.46, 1.60) | <0.001 *** |
| | 5,000 | 0.68 (0.64, 0.73) | <0.001 *** |
| | 8,000 | 0.46 (0.42, 0.50) | <0.001 *** |
| | 10,000 | 0.26 (0.23, 0.30) | <0.001 *** |
| | 15,000 | 0.25 (0.22, 0.29) | <0.001 *** |
| | 20,000 | 0.23 (0.19, 0.26) | <0.001 *** |
| | 30,000 | 0.16 (0.13, 0.19) | <0.001 *** |
| | 40,000 | 0.18 (0.15, 0.21) | <0.001 *** |
| | 50,000 | 0.21 (0.18, 0.24) | <0.001 *** |

| | | | |
|---|---:|---:|---:|
| | 80,000 | 0.21 (0.19, 0.24) | <0.001 *** |
| | 100,000 | 0.19 (0.16, 0.22) | <0.001 *** |
| | 200,000 | 0.23 (0.20, 0.25) | <0.001 *** |
| | 250,000 | 0.19 (0.17, 0.22) | <0.001 *** |
| | 261,460 | 0.20 (0.17, 0.23) | <0.001 *** |
